# Clinically silent skin involvement predicts adverse outcomes in acute myeloid leukemia

**DOI:** 10.64898/2026.12.29.26371647

**Authors:** Tucker Hansen, Clément Collignon, Christopher A. Miller, Ian Ferguson, Simona Pagliuca, Timothy J. Ley, David H. Spencer, Francesca Ferraro, David Chen

**Author notes:** **Corresponding Authors:** David Y. Chen MD PhD, Division of Dermatology, Department of Medicine, Washington University School of Medicine, Address: 660 S Euclid Ave, Saint Louis, MO, 63110, Francesca Ferraro, MD, PhD, Division of Oncology, Department of Medicine, Washington University School of Medicine, Address: 660 S Euclid Ave, Saint Louis, MO, 63110. **Competing interests:** None declared. **Data sharing statement:** Genomic data is available at dbGAP under phs000159.

## Abstract

**Background:** Extramedullary acute myeloid leukemia (eAML) is typically recognized when tissue involvement becomes clinically apparent. Whether normal-appearing tissues harbor biologically relevant occult disease remains unclear.

**Methods:** We analyzed genomic sequencing data from paired bone marrow and clinically normal lumbar skin samples from patients with newly diagnosed AML. We identified leukemia-associated mutations in marrow and quantified their mean variant allele fractions (VAFs) in paired skin. We used murine AML models to determine the location and functional capability of leukemic cells in clinically normal skin.

**Results:** After adjusting for known risk factors, higher skin VAF was independently associated with shorter event-free survival. This association was also observed in the ELN-2022 favorable-risk group. Higher skin VAF was also associated with subsequent clinically apparent extramedullary disease in skin and other organs. In some cases, leukemia-associated mutations persisted in skin after intensive induction despite marrow and peripheral blood clearance. In murine AML models, leukemic cells infiltrated normal-appearing skin at the dermal-subcutaneous junction, and full-thickness skin grafts from perfused leukemic donor mice transmitted leukemia to non-irradiated recipients.

**Conclusions:** These findings identify subclinical skin involvement as a previously unrecognized feature of AML that reflects dissemination-prone disease and suggests that clinically normal tissues harbor prognostically significant information at diagnosis.

**Key Points:** ***Main point #1:*** Extramedullary involvement is not restricted to clinically apparent disease. Normal-appearing skin may harbor leukemia-propagating cells.

***Main point #2:*** The extent of skin involvement at AML diagnosis may provide prognostic information beyond established risk factors.

## Introduction

Extramedullary acute myeloid leukemia (eAML) is diagnosed when leukemic cells that infiltrate tissues outside the marrow cause clinically apparent disease. *Leukemia cutis* (LC), the most common manifestation of eAML, refers to clinically identifiable cutaneous lesions comprised of leukemia cells that infiltrate the dermal and subcutaneous compartments^1,2^. Systematic screening for eAML is not part of routine clinical practice, and extramedullary AML involvement is not incorporated into current prognostic risk models. While LC has been associated with adverse survival outcomes in some studies^2-4^, whether clinically normal tissues harbor occult leukemic involvement at diagnosis, and whether such involvement is biologically significant, remains unknown.

Recent studies, including our own, have shown that eAML can exhibit immune editing, clonal divergence from concomitant marrow disease, and independent clonal evolution^5-7^. These observations suggest that tissue dissemination may reflect disease biology not captured by conventional genetic or clinical risk models. Here, we analyze paired marrow and clinically normal skin samples from patients with newly diagnosed AML to determine whether occult cutaneous involvement is detectable and prognostically informative. We also developed complementary murine models to ask whether leukemic cells physically infiltrate normal-appearing skin and whether skin-resident cells can serve as a source of systemic disease.

## Methods

### Human samples and sequencing analyses

Paired marrow and clinically normal skin samples at AML diagnosis underwent whole-exome or -genome sequencing as previously described^8-10^. Skin punch biopsies were obtained adjacent to the posterior iliac crest marrow biopsy sites. Founding-clone mutations were identified by review of variant allele frequency (VAF) against coverage in the bone marrow. Mean composite VAFs of these marrow-derived variants were calculated in matched skin. To enable detection of low-level involvement, skin variant calls were assessed using relaxed thresholds (minimum depth 20×, ≥5 alternate reads) followed by visual review in Integrative Genomic Viewer (IGV)^11^. Eight of 200 patients had too few marrow mutations to define the founding clone, leaving a 192-patient analytic cohort. A separate, prospective post-induction response assessment cohort (N=22) was analyzed by error-corrected sequencing^12^. AML differentiation states were assigned from available RNA sequencing data^13,14^.

### Outcomes analyses

Overall survival (OS) and event-free survival (EFS) were estimated by Kaplan-Meier and compared by log-rank test. OS was measured from diagnosis to death from any cause and EFS to first relapse or death; patients without events were censored at last follow-up. OS was not censored at allogeneic transplantation.

### Murine AML skin transplant model

Studies were conducted under Washington University IACUC approved protocols (24-0176 and 24-0161). The *Dnmt3a*^R878H^; *Flt3*-ITD (AML1) and MYC leukemia models have been previously described^15,16^. Donor mice were engrafted with 50,000 AML1 or MYC cells. Full thickness 1×1.5cm dorsal skin grafts from perfused leukemic donors were transplanted to non-irradiated syngeneic recipients.

*See Supplement for detailed methods*.

## Results and Discussion

To determine whether clinically normal skin harbors AML-associated somatic mutations at diagnosis, we analyzed paired marrow and skin whole-exome sequencing data from 200 patients with newly diagnosed AML (192 with a quantifiable dominant clone). Leukemia-associated mutations were detectable in 97% of skin samples across a broad range of VAFs, suggesting variable degrees of occult cutaneous involvement at diagnosis (Figure 1A–B, Table S1). Mean skin VAF was only weakly correlated with the absolute peripheral blood blast count (r=0.17, *p*=0.023; Figure S1).

**Figure 1.**
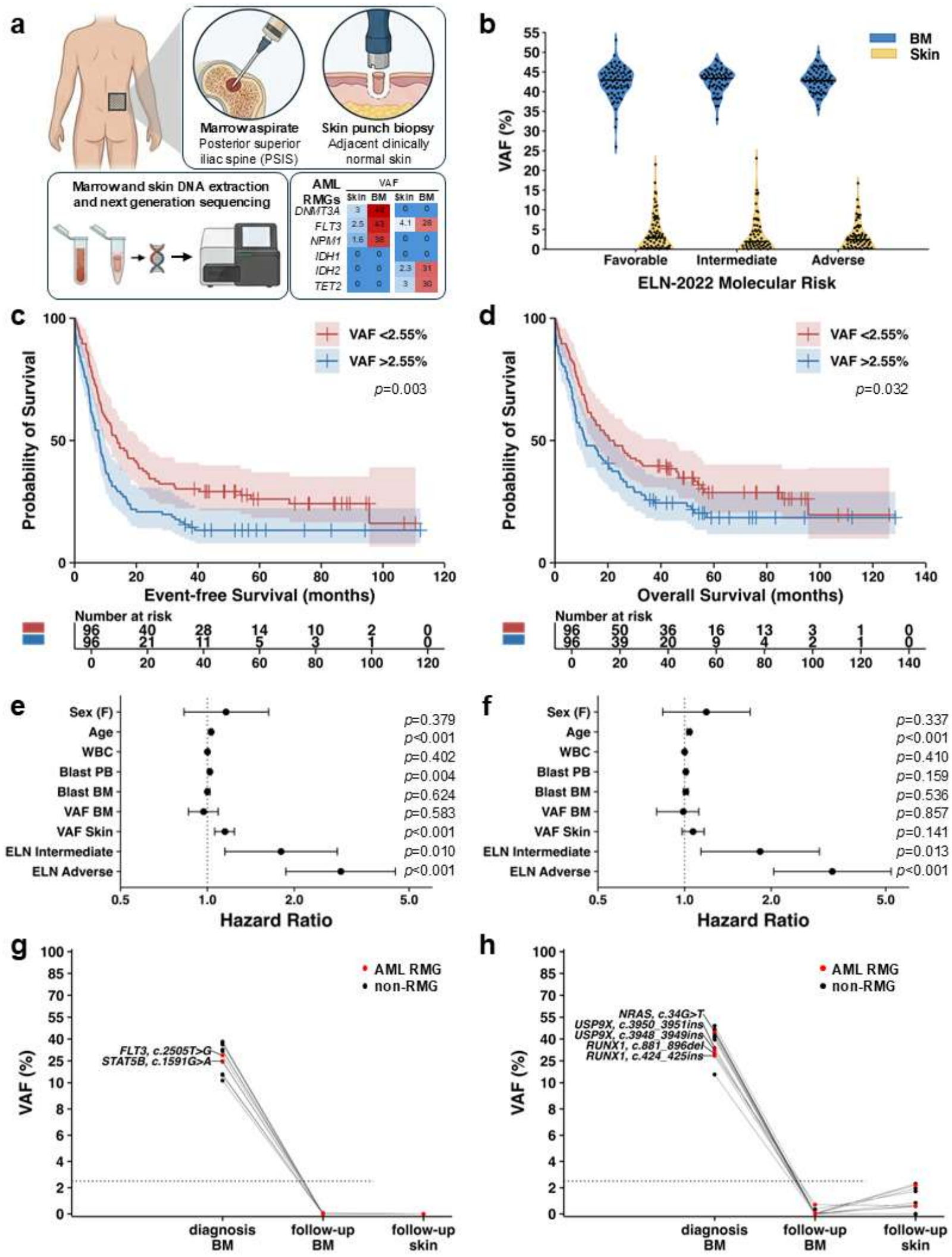
Subclinical leukemia in the skin independently predicts poor patient outcomes. **a)** Translational study outline. **b)** Leukemia-associated mutation VAF in marrow (blue) or skin (gold) by ELN-2022 risk category (N=187; 13 patients omitted due to missing skin VAF or ELN-2022 risk category). Median (solid line) VAFs 2.92%, 1.97%, 2.48%, respectively, Kruskal-Wallis *p*=0.94. Kaplan-Meier survival for **c)** event-free survival, or **d)** overall survival (95% CI bands). Cox proportional hazards models for **e)** event-free and **f)** overall survival (95% CI bars). VAFs of marrow at diagnosis, marrow and skin at day-30 follow-up response assessment after induction chemotherapy.

Skin VAF at diagnosis was associated with clinical outcomes. Patients with skin VAF below the cohort median (2.55%, N=192) had longer event-free survival (EFS; median 13.9 vs 8.1 months, log-rank *p*=0.003; Figure 1C) and overall survival (OS; 21.4 vs 11.6 months, *p*=0.032; Figure 1D) than those above it. In multivariable Cox regression, each two-percentage-point increase in skin VAF was associated with a 15% higher hazard of an EFS event (HR 1.15, 95% CI 1.06–1.24, *p*<0.001) after adjustment for age, sex, white blood cell count, peripheral and bone marrow blasts, marrow VAF, and ELN-2022 risk^17^ (N=183, Figures 1E–F, Table S5-6), but not significantly with OS (HR 1.07, 95% CI 0.98–1.17, *p*=0.141). Skin VAF did not differ by ELN-2022 risk (medians 2.92%, 1.97%, 2.48%; Kruskal-Wallis *p*=0.94; Figure 1B) yet did stratify EFS and OS within the favorable-risk subgroup (N=69; log-rank *p*=0.039 and 0.046; Figure S2) and remained independently associated with EFS (HR 1.21 per two-percentage point increase, 95% CI 1.04–1.39, *p*=0.016; Table S8). These findings suggest that occult skin involvement provides prognostic information beyond established risk factors.

Skin VAF differed across FAB subtypes, with the highest medians in M5 (4.45%, N=20) and M4 (4.13%, N=37) and the lowest in M3 (0.475%, N=18) (Figure S3A). Together, M4/M5 exceeded all other subtypes (4.13% vs 1.98%, *p*<0.0001). Monocyte-like (ρ=0.28, *p*=0.0002) and cDC-like (ρ=0.27, *p*=0.0003) expression signature^13,14^ scores correlated with skin VAF (Figure S3B-C). These patterns are consistent with the known association of monocytic differentiation with eAML^5^. In a Cox model, after adding FAB subtype, skin VAF remained independently associated with EFS (Table S9).

Higher skin VAF was also associated with subsequent development of clinically diagnosed extramedullary disease. Among 190 patients with complete follow-up data, biopsy-proven eAML was documented in 35 cases (18.4%) during the disease course. Each two-percentage-point increase in skin VAF was associated with a 21% increase in the odds of subsequent eAML (OR 1.21, 95% CI 1.04–1.41, *p*=0.014). Extramedullary sites included skin, gastrointestinal tract, cerebrospinal fluid, and serosal cavities, suggesting that occult cutaneous involvement reflects a broader propensity for leukemia dissemination. Skin-to-marrow VAF ratios varied broadly across AML-associated mutations, without consistent gene-specific enrichment (Figure S4), suggesting patient- or clone-specific dissemination rather than passive dissemination, where skin-to-marrow ratios would be expected to be tightly clustered.

We next examined the persistence of AML-associated variants in clinically normal skin following intensive induction therapy in a prospective AML cohort^12^. Of 22 patients, 15 were in molecular remission in marrow 30 days post-induction (<2.5% VAF, Table S3). Skin variants cleared in some patients (Figure 1G) but persisted at higher VAF than marrow in others (Figure 1H). Post-induction skin VAF tended to be higher in patients who subsequently relapsed (*p*=0.081, Figure S5). In 12 patients with matched post-induction blood, marrow, and skin, 6 out of 30 driver-gene variants were detected in skin but not in blood in three patients. In one of these patients, all four AML-defining variants (PTPN11 p.A72T, PTPN11 p.A72G, IDH2 p.R140Q, and NPM1 p.W288Cfs*12) were present in skin at 0.30–1.11% but undetectable in blood at 3,299–5,776X sequencing coverage, with marrow largely cleared (Table S3). This discordance argues against skin VAF simply reflecting circulating leukemia burden and supports the persistence of occult tissue involvement despite marrow clearance.

Mice transplanted with syngeneic *Dnmt3a*^R878H^ and *Flt3*-ITD AML cells (“AML1”)^16^ or primary murine hematopoietic cells overexpressing wild-type *Myc*^15^ developed leukemia (Figure 2A-B, Figure S6, Table S10). In both models as well as a patient-derived leukemia xenograft, leukemic cells were found in normal-appearing skin as discrete, extravascular aggregates at the dermal-subcutis junction (Figure 2C-D), occurring in ∼3% of examined fields of dorsal skin sections (Figure S7).

**Figure 2.**
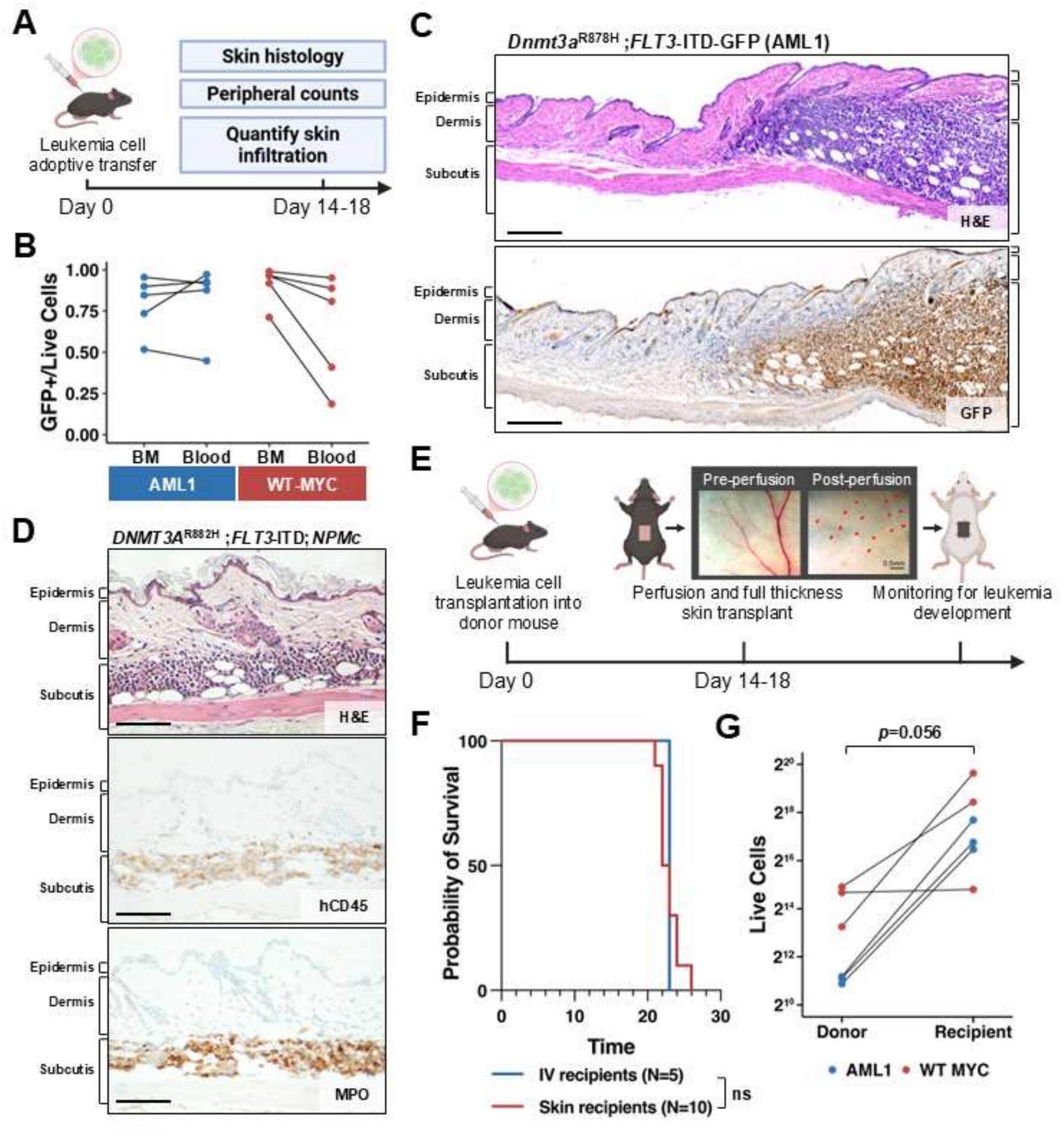
Subclinical leukemia infiltration in normal-appearing mouse skin and a model for eAML-derived relapse. **a)** Timeline of murine leukemia experiments. **b)** Leukemia burden in primary recipient mice. **c)** H&E of dorsal skin from a leukemic AML1 primary C57BL/6 mouse, basophilic leukemia infiltrates at the dermal-subcutis junction (top) and immunohistochemistry (IHC) for GFP (bottom), scale 200μm. **d)** H&E of dorsal skin from patient-derived xenograft leukemia engrafted in NSG-SGM3 mice with basophilic leukemia infiltrates at the dermal-subcutis junction (top), IHC of human CD45 (mid), and MPO (bottom), scale 100μm. **e)** Skin graft model, non-irradiated mice transplanted IV with 50k leukemia cells, perfusion-cleared grafts transplant, and disease monitoring. **f)** Kaplan-Meier survival of AML1 secondary IV recipients (N=5) and skin-graft recipients (N=10), ns is not significant. **g)** Estimated of total number of leukemia cells contained in entire dorsal skin of skin-graft donors and skin-graft recipients in AML1 and MYC models, (N=3 pairs per model, *p*=0.056).

To test whether these tissue-resident cells retain leukemogenic potential, we harvested full-thickness skin grafts from leukemic donor mice that were perfused prior to tissue collection to eliminate intravascular blood cells (Figure 2E). Grafts were transplanted onto naïve, non-irradiated albino C57BL/6J recipients (Figure 2E, S8). All graft recipients developed leukemia, with median latencies of 22.5 days for AML1 and 29.5 days for the MYC model (Figure 2F, Figure S9). Despite delay in revascularization of skin grafts^18^, skin grafting and intravenous transfer of an estimated equivalent number of leukemic cells in the AML1 model resulted in comparable disease latencies (median: 23 days, Figure 2F), whereas median leukemia latency was shorter in the intravascular MYC model (Figure S9). A perfused graft from a human xenograft leukemic donor was able to transfer leukemia to a naïve NSG-SGM3 recipient (Figure S10). These experiments demonstrate that extravascular AML cells in clinically normal skin serve as a leukemic reservoir capable of reconstituting systemic leukemia.

These findings identify subclinical AML skin involvement as an underrecognized dimension of AML at diagnosis. Skin VAF is independently associated with inferior EFS and reveals heterogeneity in favorable-risk subgroups, while murine models demonstrating anatomical and functional evidence that AML cells occupy normal-appearing skin and can transmit disease. Why this involvement typically remains clinically silent is uncertain, though this may reflect lead-time for clinically apparent leukemia cutis to develop, where effective therapy may clear occult reservoirs, or survival outcomes otherwise outpace eAML progression. In our cohort, 35 of 190 patients (18.4%) developed biopsy-proven eAML with odds rising with skin VAF (OR 1.21 per 2 points), suggesting that subclinical leukemic burden in the skin reflects a broader propensity for tissue infiltration and could inform risk-adapted surveillance strategies. Beyond its potential prognostic significance, subclinical skin involvement raises questions about the biological contribution of extramedullary niches to disease persistence. Skin is a specialized microenvironment that may impose selective pressures distinct from those within the bone marrow^19-21^, including mesenchymal progenitor cells that may protect AML stem cells during chemotherapy^22^. Whether these tissue-specific interactions enable leukemic cells to persist despite systemic therapy and contribute to subsequent disease recurrence warrants further investigation.

This study has several limitations. First, while genomic evidence of AML-associated mutations in patient skin stratifies EFS outcomes, and extramedullary leukemia residence is supported by anatomic and functional murine data, we cannot definitively establish the presence, localization, and distribution of subclinical leukemia cutis by sequencing data alone. Second, we cannot exclude non-blast myeloid cell infiltration, though co-occurrence of multiple marrow-defined leukemia mutations in the skin suggests leukemic cell infiltration. With a median skin VAF of 2.55% (∼5% of nucleated cells), routine histology is likely to be insensitive. Future studies using advanced spatial technologies are required to definitively establish subclinical leukemia cutis and may also address the clinical significance of retained skin VAF after induction therapy. Nevertheless, our findings suggest that occult tissue dissemination is an underrecognized dimension of AML biology and that clinically normal skin may provide additional prognostic information beyond existing genetic risk and standard, marrow-based assessments.

## Data Availability

All data produced in the present study are available upon reasonable request to the authors

## Author contributions

DYC and FF designed the study. TH, CC, IF, DC performed research. TH, CC, CAM, IF, SP, TJL, DHS, FF, DYC analyzed and interpreted data. TH wrote the first draft of the paper. TH, CC, CAM, SP, TJL, FF, and DYC edited the paper.

## Conflicts of interest disclosure

None of the authors have relevant conflicts of interest

## Acknowledgements

This work was supported by a Leukemia Research Foundation grant, Damon Runyon Clinical Investigator Award, American Society for Hematology ARCH, and Blood Cancer Center award to FF, and V Foundation for Cancer Research V Scholar Award to DYC. Investigators supported by the National Institutes of Health include K08 CA252632 to FF and K08 CA237727 to DYC. We are grateful to the McDonnell Genome Institute at Washington University School of Medicine for their sequencing and genomic expertise. Siteman Cancer Center is supported by NCI Cancer Center Support Grant #P30 CA91842. Sample collection for Washington University is supported by the Specialized Program of Research Excellence in Acute Myeloid Leukemia grant (P50 CA171963). We thank all the patients and families who participated in this study.

## Notes

### Competing Interest Statement

The authors have declared no competing interest.

### Author Declarations

Washington University School of Medicine Human Research Protection Office (HRPO) approved protocols 201011766 and 201606003

