## Supplement for "Clinically silent skin involvement predicts adverse outcomes in acute myeloid leukemia"

### Supplemental Methods

#### *Human studies approval*

Studies were conducted under Washington University Human Research Protection Office approved protocols 201011766 and 201606003

#### *DNA extraction from skin biopsies*

DNA was extracted directly from flash-frozen skin punch biopsies using the QIAGEN DNeasy Blood & Tissue Kit (Cat. No.: 69504) following manufacturer instructions.

#### *Mutation calling for AML genes in the bone marrow and skin*

Whole-exome or -genome sequencing was performed on paired bone marrow and clinically normal skin samples from patients with newly diagnosed AML as previously described [8]. Briefly, Illumina DNA sequencing was used to generate between 58.5 and 155.9 billion base pairs of sequence data for each of the 50 whole-genome pairs according to the procedure for library construction and whole genome sequencing described by Mardis *et al* [9]. Libraries for whole exome sequencing were constructed and sequenced on either an Illumina HiSeq 2000 or Illumina GA-IIX using 76 bp paired-end reads. Exome-captured reads were aligned to NCBI Build 36 (hg18) using Maq 0.6.8 or 0.7.1 or BWA 0.5.5 and processed following the Picard pipeline for duplicate marking and quality-score calibration. Mutations representing the founding leukemic clone were identified in bone marrow by manual review of variant allele frequency (VAF) against sequencing coverage (average depth = 704 reads), selecting the set of variants that clustered together at the dominant clone’s allele fraction. In most patients this set comprised multiple co-clustering mutations. A composite marrow VAF was defined as the mean VAF of these mutations. The same variants were then evaluated in the matched skin sample, and skin leukemia burden was quantified as the mean VAF of these marrow-defined mutations. To enable detection of low-level involvement, skin variant calls were assessed using relaxed thresholds (minimum depth 20×, ≥5 alternate reads) followed by visual review in Integrative Genomic Viewer. Of 200 patients, 8 were excluded because too few marrow mutations were present to confidently define the dominant founding clone (analytic cohort N=192).

#### *Expression signature scores for AML differentiation states*

Cell-type composition was estimated as in Beat AML 2.0 [13]. For 170 TCGA-LAML patients with available skin VAF and RNA-seq data, we scored the six van Galen et al. malignant cell-type signatures (HSC-like, Progenitor-like, GMP-like, Promonocyte-like, Monocyte-like, and cDC-like) by PLAGE on log2(library-size-corrected counts + 1) [14]. All samples were bone marrow, so they were centered and scaled as a single group. Scores were then z-transformed across patients to put the signatures on a common scale.

#### *Post-induction response assessment targeted error-corrected sequencing*

In the prospective cohort (patient_ID 201–222), founding-clone variants defined at diagnosis were genotyped at their known positions in skin, bone marrow, and peripheral blood approximately 30 days after induction by targeted error-corrected sequencing [10, 12]. Peripheral blood was available for 12 patients. Because the blood assay is a myeloid panel, analysis was restricted to variants in recurrently mutated AML driver genes; 30 variants (NPM1, FLT3, IDH1, IDH2, RUNX1, PTPN11, NRAS, RAD21, SMC1A, PHF6, and DNMT3A; median 2 per patient, range 1–5) were manually reviewed in IGV. A variant was considered detected with ≥1 alternate read after review. Median depth was 969X (skin), 1,113X (marrow), and 2,753X (blood).

##### *Generation of survival curves*

Overall survival (OS) and event-free survival (EFS) were estimated for the analytic cohort using the Kaplan-Meier method. For OS, the endpoint was death from any cause, while EFS was defined as the time from diagnosis to first occurrence of recurrence or death. Patients who had not experienced an event were censored at the date of last follow-up. Differences between survival curves were assessed using the Mantel-Cox log-rank test. All survival analyses were performed in R (version 4.3.2) using the *survival* package for Kaplan-Meier estimation and log-rank testing, with *survminer* used to generate and annotate Kaplan-Meier plots. Clinical and mutation data were imported using *readxl*, and figures were finalized and arranged using *ggplot2* and *cowplot*. For the extramedullary disease analysis, two additional patients with incomplete follow-up data were excluded (N=190).

##### *Statistical Methods*

Multivariable Cox models included sex, age, white blood cell count, peripheral blood and bone marrow blast percentage, marrow VAF, and ELN-2022 risk; skin VAF, blasts and marrow VAF were scaled per 2 percentage points. FAB subtype (excluding M6 and M7, N=3 each) was added in a sensitivity model. The association between skin VAF and eAML was assessed by univariable logistic regression (N=190; 35 events), with odds ratios reported per 2-percentage-point increase in skin VAF. Skin VAF was compared across FAB/ELN groups by Kruskal-Wallis and Mann-Whitney tests.

##### *Generation of murine leukemia model*

All animal studies were performed in accordance with institutional guidelines and approved by the Institutional Animal Care and Use Committee (IACUC) at Washington University School of Medicine. C57BL/6J mice (strain 000664), Albino C57BL/6 (C57BL/6J; $Tyr^c$*-2J*/$Tyr^c$*-2J*, strain 000058) and NSG-SGM3 (strain 013062) mice were purchased from Jackson Laboratories. The $Dnmt3a^{\mathrm{R878H}}$; *Flt3*-ITD and *Myc* leukemia models have been previously described [15, 16]. Both male and female mice between 6–10 weeks of age were included in experiments. All study mice were housed under pathogen-free conditions with access to food and water.

##### *Conditioning and primary leukemia transplantation*

Leukemia cells were resuspended in sterile phosphate-buffered saline and injected via the retro-orbital sinus under isoflurane anesthesia. For the AML1 and WT MYC models, each mouse received 50,000 viable leukemia cells. For the patient-derived xenograft model, each mouse received 1,000,000 viable leukemia cells. Mice were monitored for clinical signs of leukemia development, including weight loss and lethargy. Engraftment was assessed by peripheral blood counts (Hemavet 950, Drew Scientific) and flow cytometric detection of $GFP^+$ leukemia cells in bone marrow and peripheral blood (CytoFLEX LX, Beckman Coulter).

##### *Cardiac perfusion*

Mice were terminally anesthetized with pentobarbital (Fatal Plus; 1.3g/kg, intraperitoneal). Anesthetic depth was confirmed by absence of a withdrawal reflex to firm paw pinch, after which, a terminal blood sample was collected from the right ventricle and transferred to a blood collection tube for subsequent analysis. Mice were perfused via the left ventricle with sterile phosphate-buffered saline (PBS) delivered by a Cole-Palmer Masterflex L/S (Cole-Palmer, Vernon Hills, IL, USA) peristaltic pump through a 23-gauge butterfly needle, with concurrent incision of the right atrium to allow venous outflow. Perfusion was initiated at a rate of 3–4 mL/min for a minimum of 2 minutes; adequate right-sided perfusion was confirmed by blanching of the lungs. Adequate systemic perfusion was confirmed by a color change of the liver from dark red to tan. Perfusion was continued until the effluent ran clear, after which tissues were harvested for preparation for single-cell suspensions.

##### *Full-thickness skin transplantation*

Full-thickness dorsal skin grafts (1X1.5cm) were harvested from donor mice immediately after perfusion, briefly sterilized (70% ethanol, PBS), and kept hydrated until transplantation. Recipient mice were anesthetized with isoflurane delivered in an induction chamber (5% isoflurane, 1–1.5 L/min O2) and, once unresponsive to gentle rocking of the chamber, transferred to the surgical field with the muzzle positioned in a nose cone for maintenance anesthesia (2% isoflurane). The dorsal skin was shaved, and the graft recipient site was outlined with a surgical marker, disinfected with povidone-iodine followed by an ethanol rinse, and anesthetized using subcutaneous lidocaine. The marked skin was elevated and incised, the subcutaneous plane was dissected free, and the defined area of skin was excised to create the graft bed. Grafts were secured circumferentially with 4-0 nylon sutures. The graft was covered with petrolatum impregnated gauze, and an overlying bandage was wrapped circumferentially around the abdomen with the free ends meeting ventrally and secured with staples. Mice were placed on a heating pad during recovery from anesthesia and were subsequently housed individually to prevent disruption of the graft. Dressings and sutures were removed on day 7, and recipients were monitored daily.

##### *Quantification of leukemia tumor burden*

Single-cell suspensions were prepared from bone marrow, peripheral blood, spleen, and liver using standard protocols. Skin was minced and digested with collagenase I (45 minutes at 40°C) following brief sterilization in 70% ethanol for two minutes and PBS rinse. Red blood cells were lysed with ACK buffer. Leukemic infiltration was quantified by peripheral blood count using Drew Scientific Hemavet 950 (Drew Scientific, Plantation, FL, USA) and by flow cytometric detection of GFP-positive or mCherry-positive leukemia cells in bone marrow and peripheral blood using a CytoFLEX LX (Beckman Coulter, Brea, CA, USA) flow cytometer. Data were analyzed using FlowJo (Becton, Dickinson and Company, Franklin Lakes, NJ, USA). Differences in tissue infiltration were assessed by unpaired two-tailed t-test (GraphPad Prism v10.4.1).

### Supplemental Figures

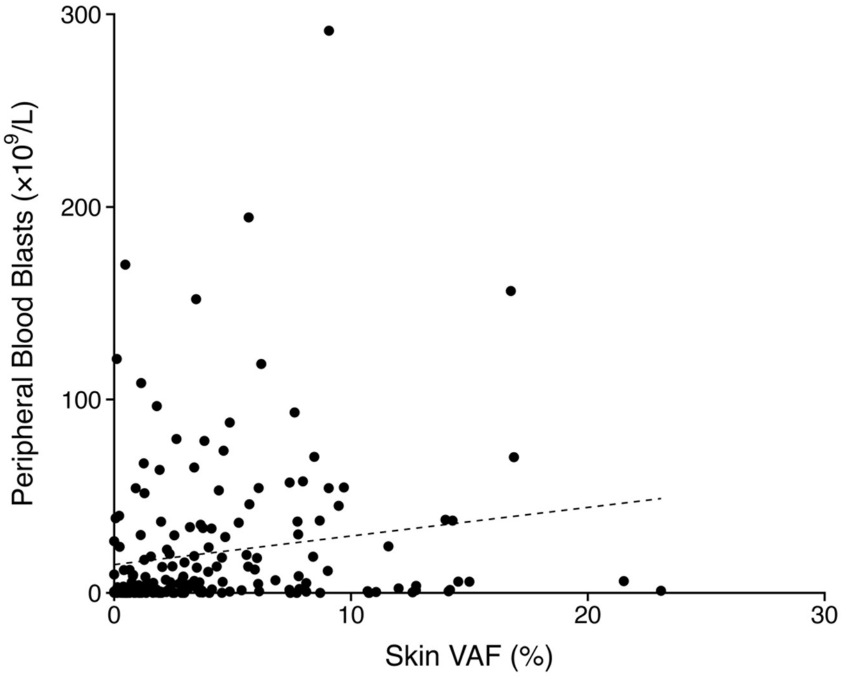


**Figure S1. Relationship between absolute peripheral blast count and skin VAF**. Scatter plot of Skin VAF of the dominant leukemia clone versus absolute peripheral blast count ($\times 10^9$/L; N=188; Pearson $r=0.17$, $p=0.023$).

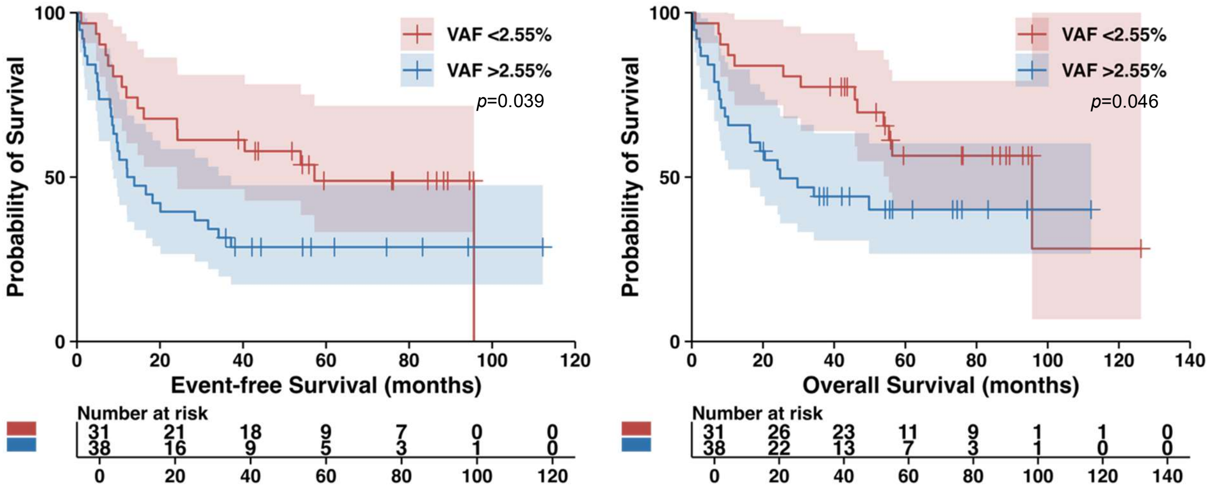


**Figure S2. Survival analysis in the ELN-2022 favorable risk subgroup**. Kaplan-Meier survival curves displaying event-free survival (left) or overall survival (right) of low (<2.55%, N=31) skin VAF group (red) and high (>2.55%, N=38) skin VAF group (blue) among subgroup of patients with favorable ELN-2022 risk, $p=0.039$ (EFS) and $p=0.046$ (OS). Shaded bands indicate 95% confidence intervals for each group.

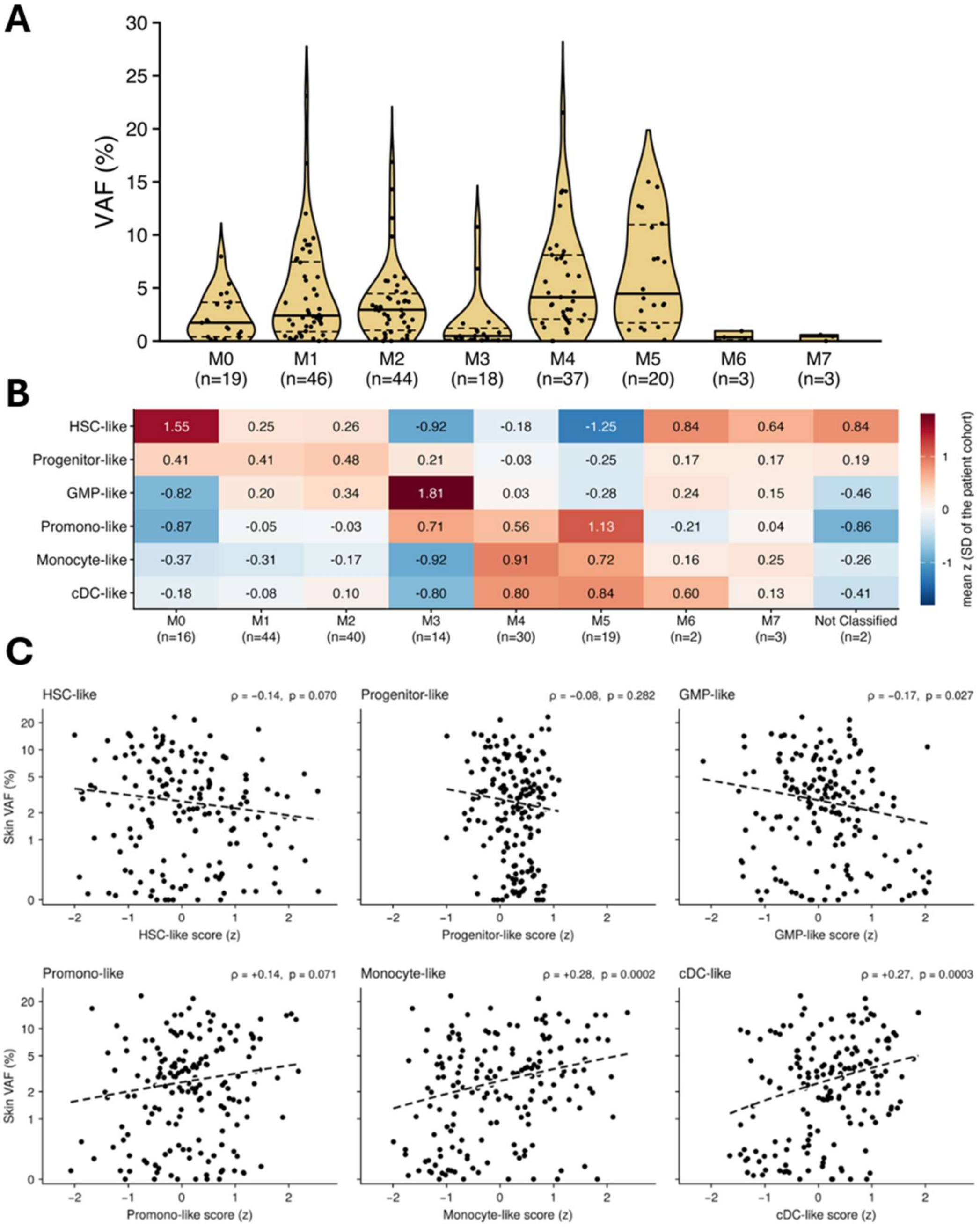


**Figure S3. Skin VAF by FAB subtype. A,** Solid lines in violin plot are median skin VAF by FAB subtype: M0=1.72%, M1=2.40%, M2=2.94%, M3=0.475%, M4=4.13%, M5=4.45; M6=0.35%, and M7=0.43%. FAB subtype not classified in 2 patients. Dashed lines are interquartile range; individual cases shown. Skin VAF differed across FAB subtypes (Kruskal-Wallis $p<0.0001$). **B,** Heatmap of mean expression z-scores from RNA-seq. **C,** Scatterplot of Skin VAF vs cell state expression signature[13,14] z-score in 170 patients with available RNA-seq and skin VAF data. Spearman correlation coefficient ($\rho$), p-values are two-sided. Dashed lines for visualization of a linear fit of log(1 + skin VAF) on score. HSC, hematopoietic stem cell; GMP, granulocyte-monocyte progenitor; cDC, conventional dendritic cell.

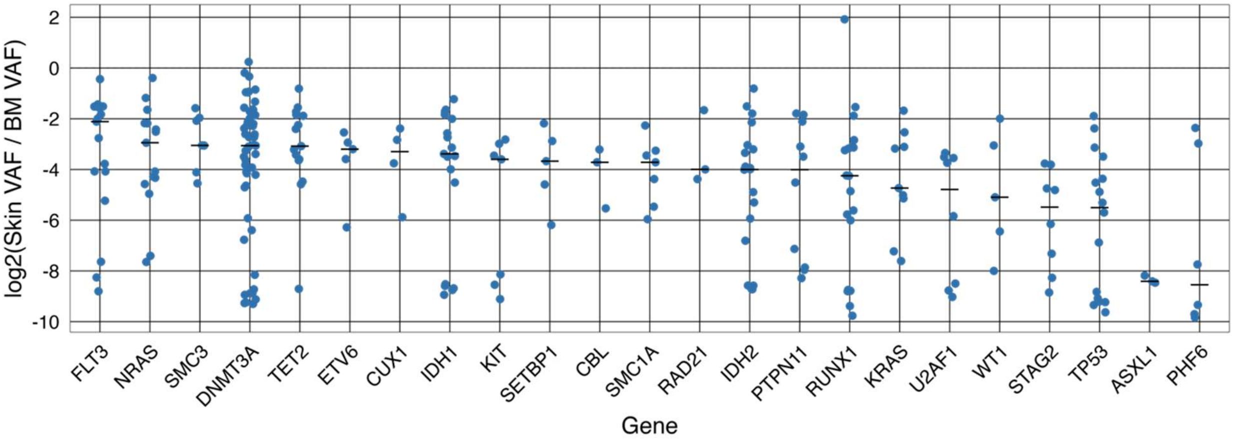


**Figure S4. Heterogeneous skin-to-marrow VAF ratios do not support mutation-specific cutaneous tropism.** Comparison of skin-to-marrow VAF ratios across AML genes in leukemia patients at diagnosis (N=192) ordered by highest skin enrichment from left to right.

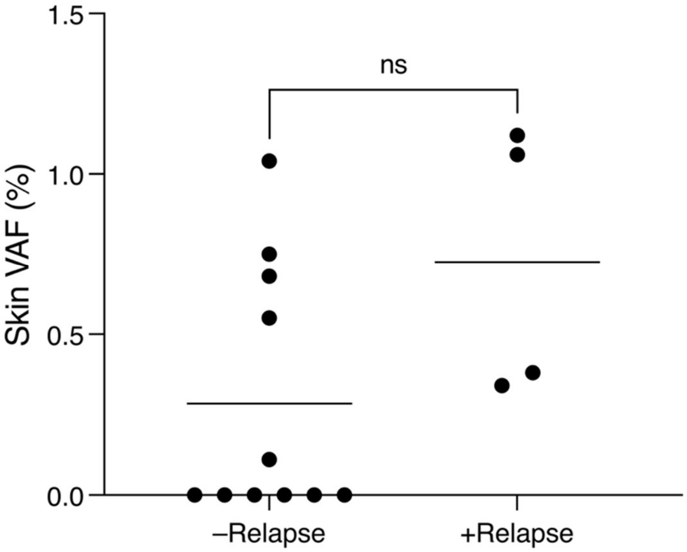


**Figure S5. Skin VAF in AML patients by relapse status**. Levels of leukemia-associated mutations in normal skin day-30 post induction chemotherapy by relapse status ($p=0.081$). Horizontal lines represent mean VAFs.

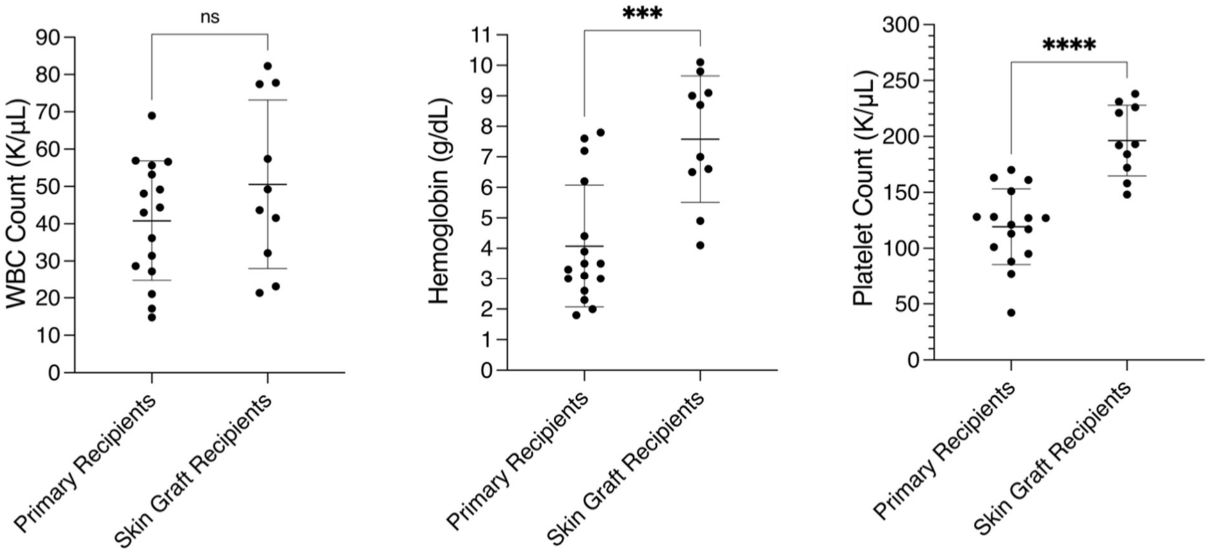



**Figure S6. Peripheral blood counts of AML1 primary recipients (N=16) and skin-graft recipients (N=10) at the time of euthanasia.** Normal ranges: WBC 1.8–10.7 K/µL, Hemoglobin 11.0–15.1 g/dL, Platelet Count 592–2972 K/µL. Significance level: ns not significant, * <0.05, ** <0.01, *** <0.001, **** <0.0001

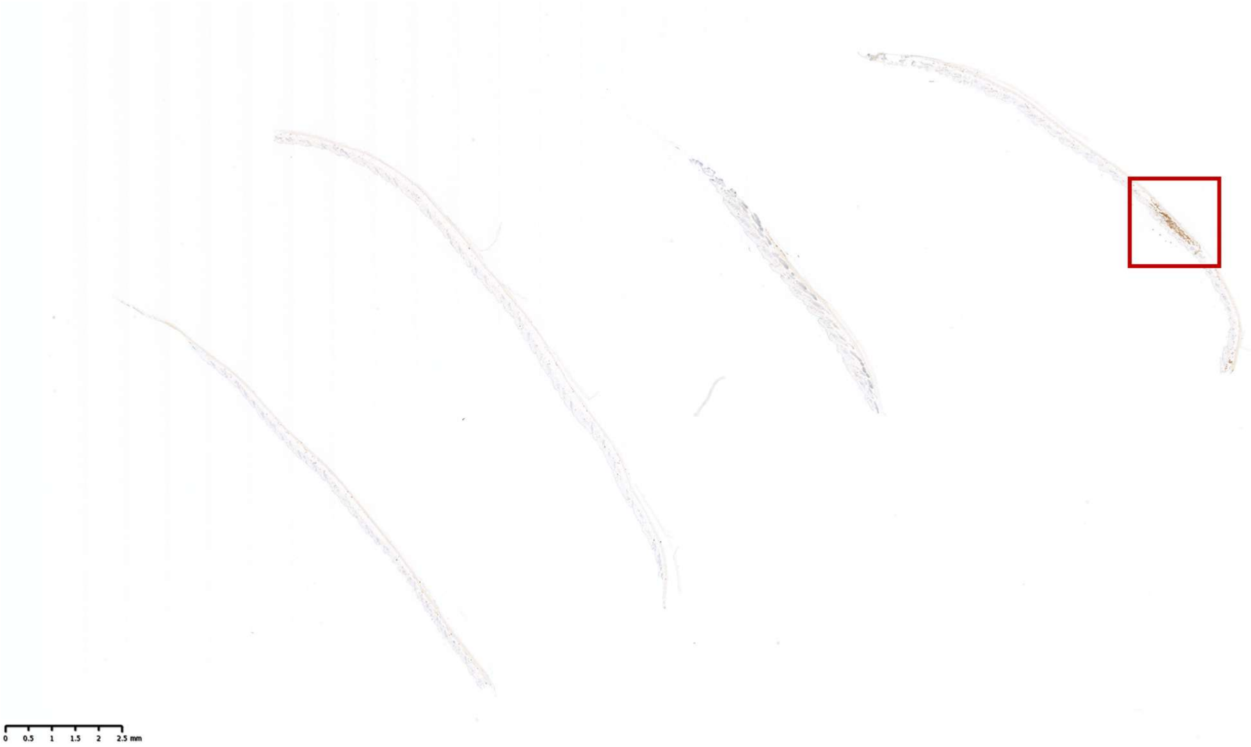


**Figure S7. Histology of murine skin in the patient derived xenograft AML model.** Whole slide image of transverse sections of dorsal skin demonstrated rarity of leukemia aggregates (red box) within largely unaffected skin. IHC for myeloperoxidase (MPO), brown highlights human leukemia cells in the xenografted mouse. Scale 2.5mm.

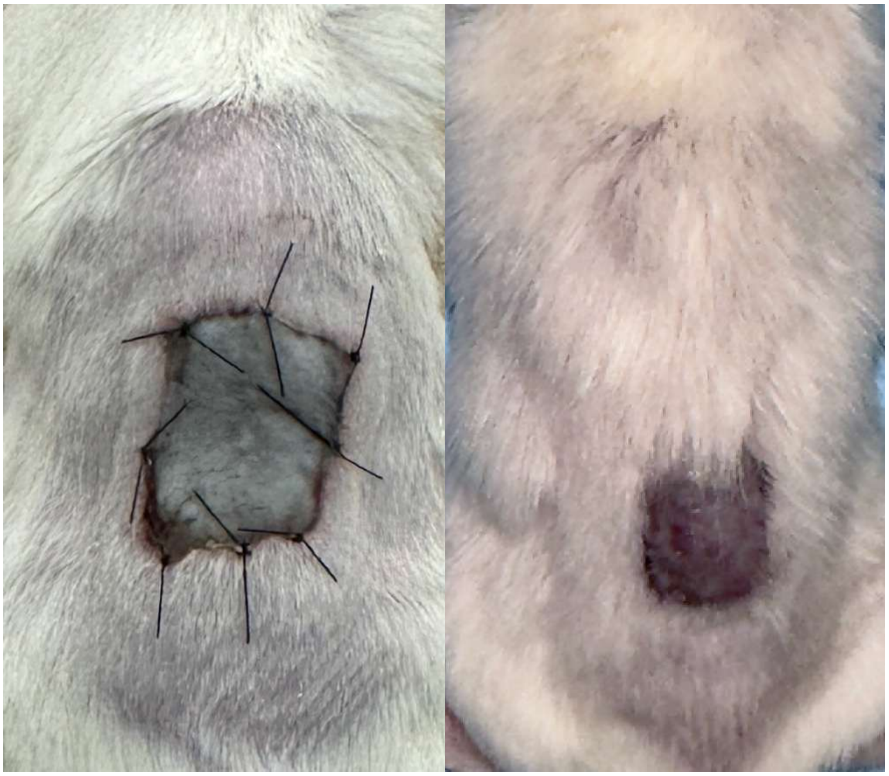

**Figure S8. Assessment of graft integrity.** Clinical images of skin-graft recipient dorsal skin day-2 post skin transplant (left) and week-3 post-transplant (right).

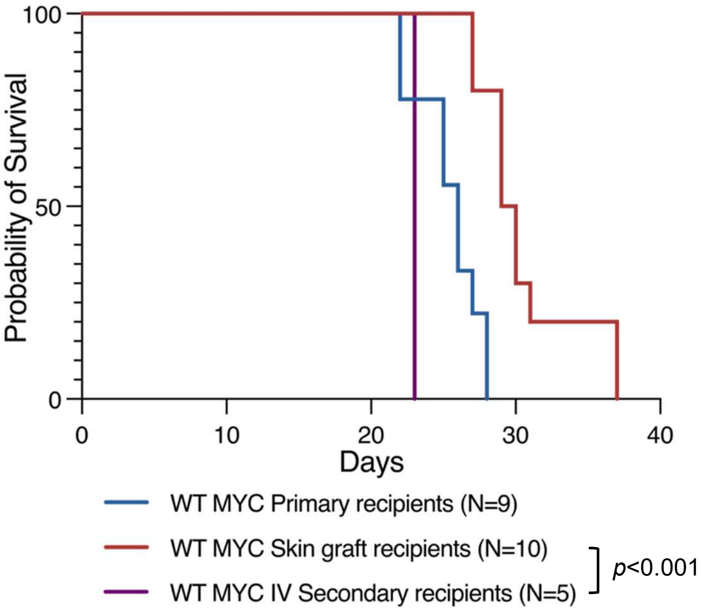


**Figure S9. Survival analysis of MYC AML primary and secondary transplanted mice.** Kaplan-Meier survival curves of primary leukemia recipients (N=9, non-irradiated subjects with 50,000 leukemia cells transplanted), skin-graft recipients (N=10, non-irradiated subjects with leukemia transplanted via skin graft), and secondary intravascular recipients (N=5, non-irradiated subjects with 5,000 leukemia cells transplanted).

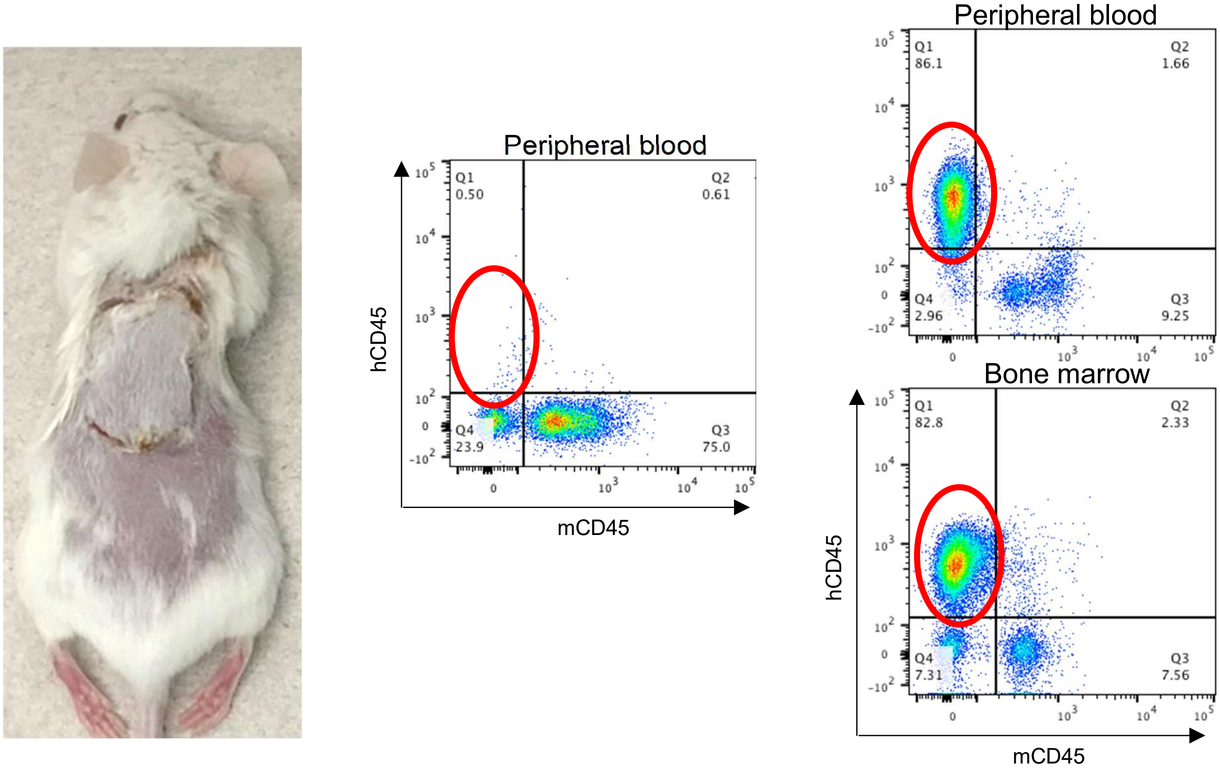


**Figure S10. Skin-grafts from mice with patient-derived AML xenografts can transmit leukemia to naïve recipients.** Representative image of an NSG-SGM3 mouse one week following skin transplantation (left). Flow cytometry plots show human leukemic cell engraftment, identified by human CD45 (hCD45) versus mouse CD45 (mCD45) staining, in the peripheral blood at one month (middle) and in the peripheral blood and bone marrow at 4.4 months (right) post-implantation. Red ovals denote the $hCD45^+$ leukemia population. Numbers within quadrants indicate percentage of gated cells.
